# Blood Biomarkers in Fatal Familial Insomnia: Longitudinal Analysis and Ultrasensitive Multiplex Profiling

**DOI:** 10.64898/2026.12.20.26371046

**Authors:** Giada Lavigna, Monica Favagrossa, Ilaria Raimondi, Laura Pasetto, Elisa Bianchi, Eleonora Busani, Liviu Soltuzu, Isabel M. Houtkamp, Sanne Abeln, Giuseppe Bufano, Fabio Moda, Marcella Catania, Giuseppe Di Fede, Ignazio Roiter, Vladimiro Artuso, Joaquín Castilla, Hasier Eraña, Izaro Kortazar-Zubizarreta, Gianluigi Forloni, Valentina Bonetto, Roberto Chiesa

## Abstract

**Background:** Fatal familial insomnia (FFI) is a rapidly progressive, invariably fatal genetic prion disease caused by the *PRNP* D178N-129M mutation. Validated blood biomarkers for disease onset and progression are lacking. We aimed to characterize circulating protein changes in presymptomatic and symptomatic FFI.

**Methods:** We analyzed 330 longitudinal plasma and serum samples from 59 individuals: 32 mutation carriers (9 phenoconverters) and 27 non-carrier relatives. Samples were classified as non-carriers (NC), healthy carriers (HC), early FFI (within 2 months before or at diagnosis, or during the first 10% of the clinical phase), or established FFI. Seven biomarkers were measured using ultrasensitive immunoassays; 88 samples underwent NULISAseq profiling.

**Results:** Mean NfL levels increased across groups, from 8.38 pg/mL in NC and 8.61 pg/mL in HC to 29.4 pg/mL in early and 61.6 pg/mL in established FFI (P<0.0001). However, phenoconverters showed no consistent pre-onset increase. GFAP was elevated in established FFI versus HC (311.9 vs 203.9 pg/mL; P=0.0012) and NC (189.2 pg/mL; P=0.0004). BD-tau was elevated in early and established FFI versus NC and HC, with no difference between symptomatic groups. Other targeted biomarkers showed no significant differences. NULISAseq identified 28, 1, and 25 differentially abundant proteins in HC versus NC, early FFI versus HC, and established FFI versus HC, respectively (FDR<0.05), but no consistent trajectory predicted conversion.

**Conclusions:** NfL is a robust marker of symptomatic FFI, increasing across disease stages. GFAP and BD-tau also distinguish symptomatic disease. Multiplex profiling reveals molecular alterations in asymptomatic carriers, but no blood-based predictor of phenoconversion was identified.

## Introduction

Prion diseases are rare, rapidly progressive neurodegenerative disorders that are invariably fatal. They are caused by the misfolding of the cellular prion protein into a pathogenic isoform. Currently, no effective therapies are available, and both diagnostic delays and rapid disease progression complicate the development of clinically meaningful treatments ^1^.

Approximately 15% of human prion diseases are linked to inherited mutations in the *PRNP* gene many of which show high penetrance, placing carriers at significant lifetime risk of disease onset ^2,3^. This population is especially suitable for preventive interventions aimed at delaying or averting disease. However, clinical trial design in this group faces major hurdles due to the wide heterogeneity in age of onset, disease duration, and symptomatology ^3,4^.

The DOXIFF study (Eudra CT: 2010-022233-28; ClinicalTrials.gov ID: NCT04846335) is the only preventive clinical trial conducted to date in asymptomatic *PRNP* mutation carriers ^5,6^. This trial was designed to evaluate whether long-term doxycycline treatment could delay or prevent disease onset in individuals carrying the highly penetrant *PRNP* D178N mutation in cis with methionine at codon 129 (D178N-129M), which causes fatal familial insomnia (FFI) ^7,8^. FFI typically manifests in midlife with progressive insomnia, autonomic dysfunction, and cognitive decline, culminating in death within 1-2 years. Individuals who are homozygous for methionine at codon 129 (MM129) generally show faster disease progression than those who are heterozygous for methionine and valine (MV129). Given the rarity of FFI and ethical constraints, a randomized, placebo-controlled design was not feasible. Moreover, the absence of validated prodromal biomarkers or surrogate endpoints necessitated initiating treatment well in advance of the predicted onset age and comparing incidence rates to historical data ^5^.

Apart from DOXIFF, no other preventive trials are ongoing in FFI or other genetic prion diseases. A critical limitation remains the lack of reliable biomarkers measurable in easily accessible biofluids to identify individuals nearing disease onset and/or to monitor treatment response. Such biomarkers would greatly enhance the feasibility and efficiency of preventive trial designs ^9^.

Previous studies have shown pre-onset increases in cerebrospinal fluid (CSF) and plasma neurofilament light (NfL) and glial fibrillary acidic protein (GFAP) in some slow-progressing genetic prion diseases, such as those involving the P102L mutation ^10^, but prodromal signatures remain poorly defined, particularly in fast-progressing mutations such as D178N ^10–16^.

In this study, we investigated NfL, GFAP, BD-tau and other biomarkers of neurodegeneration and neuroinflammation in longitudinal blood samples of a well-characterized cohort of D178N mutation carriers, including individuals enrolled in the DOXIFF study in northern Italy and in a natural history study in Spain, where the Basque Country harbors a large number of FFI families ^17^. This cohort included individuals who transitioned from the asymptomatic to symptomatic phase. Alongside targeted protein assays, we employed NULISAseq, a highly sensitive, multiplexed proteomic platform, to identify additional potential biomarkers for early detection and disease monitoring.

## Methods

### Study Cohort

The study cohort included carriers of the *PRNP* D178N-129M mutation and non-carriers belonging to the same families, who were followed longitudinally, with blood samples collected approximately every 6–12 months from May 2017 through July 2025 (Supplementary Fig. S1). The number and timing of available samples varied among participants because of death during follow-up or unavailability at scheduled collection visits; consequently, not all participants contributed samples at every planned time point. *PRNP* genotyping was performed in all participants, including individuals unaware of their genetic status; procedures implemented to prevent self-identification have been described ^5,6^. All participants provided written informed consent, and sample collection was conducted under protocols approved by the relevant ethics committees: ASL 9, Treviso (subsequently AULSS 2 Marca Trevigiana; approval no. 0061811); Fondazione IRCCS Istituto Neurologico Carlo Besta, Milan (protocol number CE Besta 37/2011); and Basque Country Ethics Committee (CEIm-E) (protocol numbers PI2018195 and PI2024039).

During follow-up, nine mutation carriers developed FFI (seven Italian and two Spanish). Some participants were first sampled after disease onset and therefore had no available presymptomatic samples. Samples from these individuals were included in the analyses if at least one blood sample had been collected during the symptomatic phase.

FFI samples were classified as early FFI or established FFI according to the timing of collection relative to clinical diagnosis and the total duration of the clinical phase. Early FFI included samples collected within the two months preceding diagnosis, at diagnosis, or during the first 10% of the interval between diagnosis and death. Established FFI included samples collected beyond this initial period.

### Blood sample collection and processing

Peripheral venous blood samples were collected at approximately 6-month intervals. At the initial visit, an additional EDTA-anticoagulated whole-blood sample was obtained for *PRNP* genotyping. For plasma preparation, blood was collected into K3-EDTA tubes and centrifuged at 2,000 × g for 10 min, preferably at 4°C, within 2 h of collection. For serum preparation, blood was collected into tubes containing a clot activator, allowed to clot for at least 30 min at room temperature, and then centrifuged at 2,000 × g for 10 min. Plasma and serum were each divided into three aliquots (at least 0.5 mL each) and rapidly frozen at −70°C (or −20°C when −70°C was unavailable) until transfer to the biobank, where samples were stored at −70°C.

### Targeted Biomarker Assays

NfL (#104364, Quanterix), GFAP (#102336, Quanterix) and brain-derived tau (BD-tau; #104797, Quanterix) were measured in 25 μL of plasma sample using the Simoa® SR-X analyzer (Quanterix), following the manufacturer’s instructions. The levels of cyclophilin A (PPIA; #EH138RB, Invitrogen) and chitinase-3-like protein 1 (YKL-40; #DC3L10, R&D system) were measured using ELISA-based platforms in 50 μL and 10 μL plasma samples respectively, according to the manufacturer’s instructions. The levels of matrix metalloproteinase-9 (MMP-9; #AL3138C, Revvity) and α-synuclein (α-syn; #ALSU-TASYN-B500) were measured using AlphaLISA Ensight platform in 5 μL plasma samples, according to the manufacturer’s instructions.

NfL, GFAP and BD-tau were measured in all available samples, whereas α-syn, YKL-40, MMP-9 and PPIA were initially assessed in a subset of samples. As no clear evidence of group differences emerged from these initial analyses, measurements of these biomarkers were not extended to the remaining samples. No imputation was performed; analyses were based on available measurements, and samples without a measurement for a given biomarker were excluded from the corresponding analysis.

### NULISAseq Analysis

A subset of 88 samples, including 37 healthy D178N mutation carriers, 15 symptomatic carriers and 36 non-carriers, was profiled using the NULISAseq CNS Disease Panel 120 (Alamar Biosciences), which combines nucleic acid-linked immunoassays with sequencing readout via the ARGO™ HT platform. The panel includes markers of neurodegeneration, synaptic function, glial activity, and inflammation. Raw read counts were normalized using internal control (IC) and inter-plate control (IPC) metrics and log2-transformed to generate NULISA Protein Quantification (NPQ) values. Targets were considered detectable if more than 50% of samples exceeded the limit of detection (LOD). The median intra-plate coefficient of variation (CV) was 8.39%, confirming assay precision.

### Statistical Analysis

Statistical analyses of targeted biomarkers were performed using SAS 9.4 (SAS Institute, Cary, NC, USA). All tests were two-sided, and statistical significance was defined as p < 0.05. To account for repeated measurements within individuals, linear mixed-effects models with a random intercept for participant were used to assess differences in biomarker levels across clinical groups. Clinical group was defined as non-carriers (NC), healthy mutation carriers (HC), early FFI, and established FFI, with the latter two categories representing symptomatic disease stages. Time since the first available sample available for each participant (time=0) expressed in months, was included as fixed effect and individual participant as random effect. Different models were used for each biomarker, and clinical group x time interaction was evaluated to determine whether biomarker trajectories (slopes) differed among groups; when the interaction was not statistically significant, it was excluded from the final model. Mean estimated biomarker levels for each clinical group at time=0 were reported with 95% confidence intervals (CI). When a significant main effect of clinical group was detected, pairwise comparisons were performed as contrasts in the linear mixed model. Differences in mean estimated biomarker levels (at time=0), with 95% CI and p-values were reported. No multiple comparisons adjustments were made, given the low sample size and the exploratory nature of the study. In case of a markedly non-normal distribution of model residuals, data transformations were applied to raw data.

Differential protein abundance was assessed using normalized protein quantification (NPQ) values from NULISAseq data and the limma-voom workflow ^18^. Given the limited sample size, repeated measurements from the same individual within a given clinical condition were included as separate observations, rather than being aggregated at the participant level. To account for potential differences between plasma and serum, sample type was included in the model as a covariate of no direct interest ^19^. Differential abundance between clinical groups was assessed using linear models implemented within the limma framework. The design matrix included clinical condition and sample type as factors, according to the following model: abundance ∼ 0 + condition + sample_type. Clinical condition had four levels (non-carrier, healthy carrier, early FFI, and established FFI), while sample type had two levels (plasma and serum). P values were adjusted for multiple comparisons using the Benjamini–Hochberg false discovery rate (FDR) procedure, with FDR < 0.05 considered statistically significant.

Sample sizes for individual comparisons are reported in the text or figure legends. Given the rarity of FFI and the exploratory nature of the proteomic analyses, no formal sample-size calculation was performed, and no minimum log2 fold-change threshold was imposed.

## Results

Fifty-nine participants contributed at least one blood sample, 48 at least two, and 39 at least three. Of these, 32 harbored the D178N mutation (carriers), whereas 27 were non-carriers (Table 1). The groups were well matched for age range and sex distribution. The median follow-up time was 30 months (IQR 12-60). A total of 330 blood (plasma or serum) samples were analyzed.

**Table 1.** Demographic Characteristics of the Cohort.

| **Group** | **N** | **Sex** | **Age (yr)<sup>a</sup>** | **IQR** | **Follow-up (mo)<sup>b</sup>** | **IQR** | **Blood samples** | ***PRNP* codon 129** |
|---|---|---|---|---|---|---|---|---|
| **Carriers** | 32 | 15M/17F | 51.26 | 42.47 - 55.54 | 23.98 | 7.62 - 54.04 | 149 | 23 MM<br>9 MV<br>- |
| **Non-carriers** | 27 | 13M/14F | 53.41 | 44.5 - 58.03 | 42.05 | 17.02 - 66.04 | 181 | 13 MM<br>10 MV<br>4 VV |

<sup>a</sup> Age at last blood collection; median.
<sup>b</sup> Months from first to last blood collection; median.

NfL levels differed significantly across clinical groups and increased with symptomatic disease progression. The main effect of clinical group was significant (p<0.0001), indicating differences in NfL levels among non-carriers, healthy carriers, early FFI and established FFI. NfL levels were significantly elevated in both early and established FFI compared with both non-carriers and healthy carriers (Tables 2 and 3; Fig. 1A). NfL levels were also higher in established FFI than in early FFI (Tables 2 and 3; Fig. 1A). The effect of time was significant (P = 0.0266), with NfL levels increasing over time (slope = 0.04 pg/mL per month). However, the clinical group × time interaction was not significant, suggesting that the rate of increase did not differ significantly among clinical groups.

**Figure 1.**
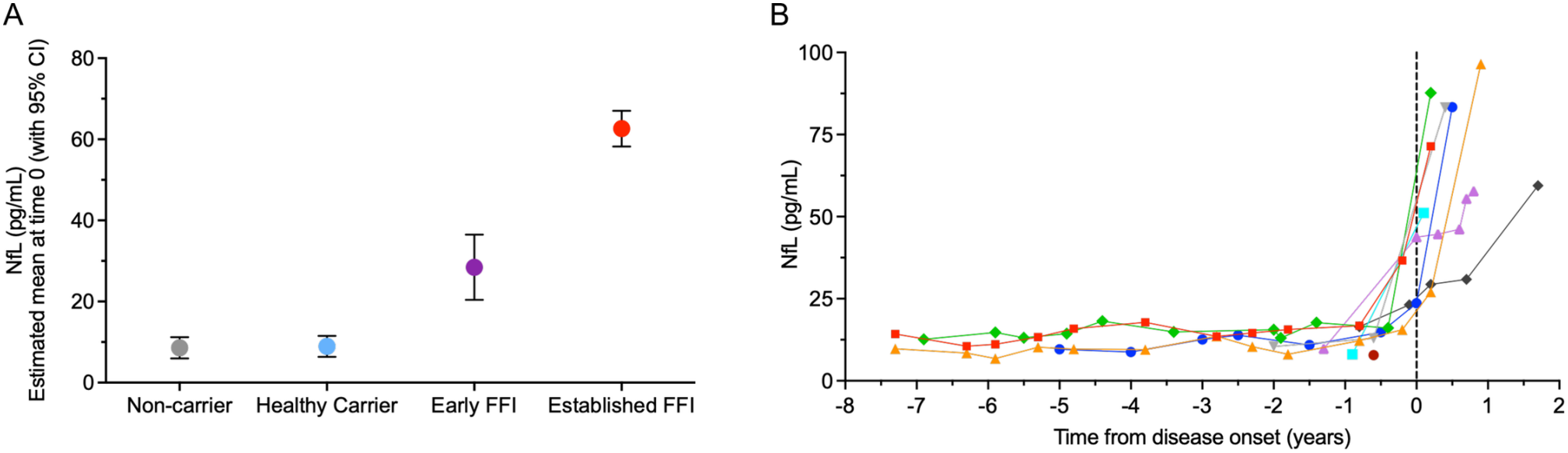
Blood NfL dynamics in FFI. (A) NfL levels (estimated means and 95% CI from linear mixed model) in non-carriers and carriers of the FFI mutation asymptomatic (healthy carriers), at onset (Early FFI) and during the advanced phase of disease (Established FFI). (B) Longitudinal trajectories of individual phenoconverters. Each trajectory represents serial NfL measurements from a single individual for whom at least one presymptomatic sample was available.

**Table 2.** Estimated means with 95% confidence limits from linear mixed models for targeted biomarkers.

| **NfL** |  |  |  |  |
| **Clinical Group** | **Estimated Mean** | **Standard error** | **Lower 95% CL** | **Upper 95% CL** |
|---|---|---|---|---|
| Non-carriers | 8.59 | 1.33 | 5.97 | 11.22 |
| Healthy carriers | 8.93 | 1.31 | 6.36 | 11.51 |
| Early FFI | 28.45 | 4.08 | 20.41 | 36.49 |
| Established FFI | 62.63 | 2.23 | 58.23 | 67.02 |
| **GFAP** |  |  |  |  |
| **Clinical Group** | **Estimated Mean** | **Standard error** | **Lower 95% CL** | **Upper 95% CL** |
| Non-carriers | 188.99 | 22.90 | 143.88 | 234.1 |
| Healthy carriers | 207.11 | 20.83 | 166.07 | 248.14 |
| Early FFI | 247.82 | 46.09 | 157.02 | 338.63 |
| Established FFI | 306.24 | 30.25 | 246.63 | 365.84 |
| **BD-tau** |  |  |  |  |
| **Clinical Group** | **Estimated Mean** | **Standard error** | **Lower 95% CL** | **Upper 95% CL** |
| Non-carriers | 3.95 | 0.47 | 3.03 | 4.88 |
| Healthy carriers | 4.41 | 0.43 | 3.56 | 5.26 |
| Early FFI | 6.29 | 0.85 | 4.61 | 7.96 |
| Established FFI | 7.01 | 0.60 | 5.83 | 8.20 |
| **α-syn** |  |  |  |  |
| **Clinical Group** | **Estimated Mean** | **Standard error** | **Lower 95% CL** | **Upper 95% CL** |
| Non-carriers | 74.57 | 9.74 | 55.36 | 93.78 |
| Healthy carriers | 90.84 | 7.17 | 76.69 | 104.99 |
| Early FFI | 101.72 | 15.68 | 70.80 | 132.64 |
| Established FFI | 90.86 | 10.09 | 70.96 | 110.76 |
| **YKL-40** |  |  |  |  |
| **Clinical Group** | **Estimated Mean** | **Standard error** | **Lower 95% CL** | **Upper 95% CL** |
| Non-carriers | 8.29 | 0.68 | 6.92 | 9.66 |
| Healthy carriers | 7.42 | 0.46 | 6.49 | 8.35 |
| Early FFI | 7.16 | 0.78 | 5.60 | 8.71 |
| Established FFI | 7.83 | 0.55 | 6.74 | 8.93 |
| **MMP-9** |  |  |  |  |
| **Clinical Group** | **Estimated Mean** | **Standard error** | **Lower 95% CL** | **Upper 95% CL** |
| Non-carriers | 93.01 | 41.99 | 7.38 | 178.64 |
| Healthy carriers | 64.00 | 29.52 | 3.79 | 124.21 |
| Early FFI | 100.31 | 35.84 | 27.21 | 173.41 |
| Established FFI | 120.47 | 33.50 | 52.15 | 188.79 |
| **PPIA** |  |  |  |  |
| **Clinical Group** | **Estimated Mean** | **Standard error** | **Lower 95% CL** | **Upper 95% CL** |
| Non-carriers | 11.71 | 3.87 | 3.94 | 19.47 |
| Healthy carriers | 13.03 | 3.18 | 6.65 | 19.41 |
| Early FFI | 2.00 | 8.22 | -14.48 | 18.49 |
| Established FFI | 14.53 | 5.72 | 3.05 | 26.01 |

Estimated mean in pg/mL, YKL-40 is transformed in natural logarithmic scale to normalize model residuals

**Table 3.** Pairwise comparisons for biomarkers with significant clinical stage main effect in linear mixed models.

| **NfL** |  |  |  |  |  |  |
| **Comparison** |  | **Difference** | **Standard** | **Lower 95% CL** | **Upper 95% CL** | **p-value** |
|---|---|---|---|---|---|---|
| Non-carrier | Healthy Carrier | -0.34 | 1.74 | -3.76 | 3.07 | 0.8437 |
| Non-carrier | Early FFI | -19.86 | 4.17 | -28.08 | -11.64 | <.0001 |
| Non-carrier | Established FFI | -54.04 | 2.46 | -58.88 | -49.19 | <.0001 |
| Healthy Carrier | Early FFI | -19.52 | 4.02 | -27.43 | -11.61 | <.0001 |
| Healthy Carrier | Established FFI | -53.69 | 2.30 | -58.22 | -49.17 | <.0001 |
| Early FFI | Established FFI | -34.17 | 4.26 | -42.55 | -25.79 | <.0001 |
| **GFAP** |  |  |  |  |  |  |
| **Comparison** |  | **Difference** | **Standard** | **Lower 95% CL** | **Upper 95% CL** | **p-value** |
| Non-carrier | Healthy Carrier | -18.11 | 30.34 | -77.89 | 41.66 | 0.5511 |
| Non-carrier | Early FFI | -58.83 | 50.36 | -158.04 | 40.39 | 0.2439 |
| Non-carrier | Established FFI | -117.24 | 36.65 | -189.46 | -45.03 | 0.0016 |
| Healthy Carrier | Early FFI | -40.71 | 43.18 | -125.79 | 44.36 | 0.3467 |
| Healthy Carrier | Established FFI | -99.13 | 28.63 | -155.54 | -42.72 | 0.0006 |
| Early FFI | Established FFI | -58.41 | 45.47 | -148 | 31.17 | 0.2002 |
| **BD-tau** |  |  |  |  |  |  |
| **Comparison** |  | **Difference** | **Standard** | **Lower 95% CL** | **Upper 95% CL** | **p-value** |
| Non-carrier | Healthy Carrier | -0.45 | 0.63 | -1.70 | 0.7891 | 0.4723 |
| Non-carrier | Early FFI | -2.33 | 0.95 | -4.21 | -0.45 | 0.0152 |
| Non-carrier | Established FFI | -3.06 | 0.7435 | -4.52 | -1.59 | <.0001 |
| Healthy Carrier | Early FFI | -1.88 | 0.77 | -3.40 | -0.36 | 0.0158 |
| Healthy Carrier | Established FFI | -2.60 | 0.55 | -3.69 | -1.52 | <.0001 |
| Early FFI | Established FFI | -0.73 | 0.82 | -2.35 | 0.90 | 0.3785 |

Given the significant differences in NfL levels between FFI patients (early and established) and both healthy carriers and non-carriers, we performed subgroup analyses restricted to FFI patients to assess the effects of codon 129 genotype and doxycycline treatment. Linear mixed-effects models including time and either codon 129 genotype or doxycycline treatment as fixed effects were used. There was no significant difference in NfL levels between individuals homozygous for methionine at codon 129 (MM129) and heterozygous individuals (MV129) (genotype main effect, P = 0.3425; estimated NfL level at time 0: 63.67 pg/mL, 95% CI 44.14–83.22 in MM129 and 52.32 pg/mL, 95% CI 31.91–72.72 in MV129). Similarly, no significant difference in NfL levels was observed between doxycycline-treated and untreated FFI patients (treatment main effect, P = 0.6758; estimated NfL level at time 0: 51.04 pg/mL, 95% CI 10.27–91.81 in treated patients and 58.73 pg/mL, 95% CI 42.43–75.02 in untreated patients).

To better capture presymptomatic dynamics, we analyzed longitudinal samples from mutation carriers who developed FFI (phenoconverters). When phenoconverters samples were stratified according to time to symptom onset (> 1 year vs. ≤ 1 year), there were no differences in NfL concentrations (estimated NfL level at time 0: 11.71 pg/mL, 95% CI 8.31-15.10 in >1 year and 13.46 pg/mL, 95% CI 7.85-19.08 in ≤ 1 year; p=0.2076 for time to symptoms onset main effect). Longitudinal trajectories of individual phenoconverters showed that NfL levels remained low and stable for years before increasing sharply around clinical onset, with a further increase during the symptomatic phase (Fig. 1B). Together, these findings identify NfL as a sensitive marker of symptomatic FFI, with a pronounced increase at clinical onset, but no consistent progressive increase during the presymptomatic period.

Plasma GFAP levels have previously been reported to rise during the presymptomatic stage of slowly progressive genetic prion diseases, but not in the rapidly progressing forms ^10^. In our FFI cohort, the main effect of clinical group was significant (p=0.0020), indicating differences in GFAP levels among non-carriers, healthy carriers, early FFI and established FFI. Pairwise comparisons showed a significant increase in GFAP only in established FFI patients compared with both non-carriers and healthy carriers (Table 2, Table 3, Fig. 2A).

**Figure 2.**
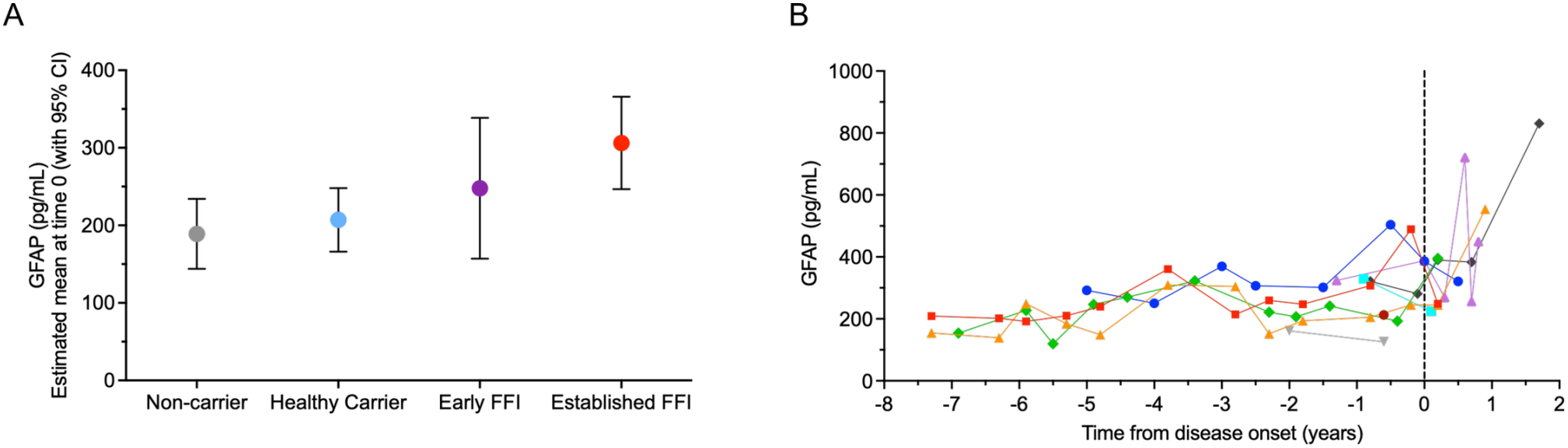
Blood GFAP dynamics in FFI. (A) GFAP levels (estimated means and 95% CI from linear mixed model) in non-carriers and carriers of the FFI mutation asymptomatic (healthy carriers), at onset (Early FFI) and during the advanced phase of disease (Established FFI). (B) Longitudinal trajectories of phenoconverters for whom at least one presymptomatic sample was available for analysis.

The effect of time was also significant (p<0.0001), with GFAP levels increasing over time (slope=1.34/month), but there was no significant clinical group × time interaction, indicating no significant differences in the rate of change among clinical groups. Longitudinal trajectories in phenoconverters showed an increase in GFAP near clinical onset in only two of nine individuals, whereas the remaining converters showed no consistent increase around phenoconversion (Fig. 2B).

Plasma BD-tau has been shown to be a valuable biomarker for Creutzfeldt-Jakob disease (CJD) prognostication, outperforming NfL ^20^, and to be also elevated in rapidly progressive genetic prion disease ^21^. In the linear mixed model for BD-tau, the main effect of clinical group was significant (p<0.0001), indicating differences in BD-tau levels among non-carriers, healthy carriers, early FFI and established FFI. Pairwise comparisons showed that BD-tau levels were significantly elevated in both early and established FFI compared with both non-carriers and healthy carriers (Table 2, Table 3, Fig. 3A). The effect of time was also significant (p=0.0004), with BD-tau levels increasing over time (slope=0.013/month), but there was no significant clinical group x time interaction, indicating no significant differences in the rate of change among clinical group. Longitudinal BD-tau trajectories in phenoconverters were variable, with no consistent increase around symptom onset (Fig. 3B).

**Figure 3.**
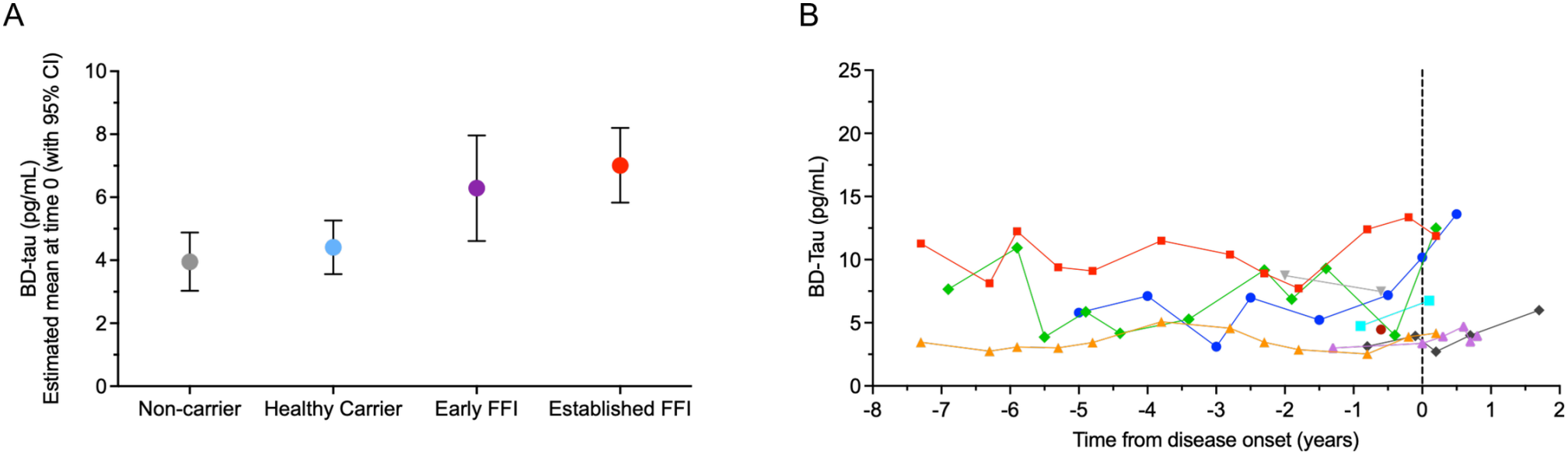
Blood BD-tau dynamics in FFI. (A) BD-tau levels (estimated means and 95% CI from linear mixed model) in non-carriers and carriers of the FFI mutation asymptomatic (healthy carriers), at onset (Early FFI) and during the advanced phase of disease (Established FFI). (B) Longitudinal trajectories of phenoconverters for whom at least one presymptomatic sample was available for analysis.

Targeted assays for additional potential biomarkers of neurodegeneration and neuroinflammation in prion disease, including α-syn ^22^, YKL-40 ^23,24^, MMP-9 ^25^ and PPIA ^26,27^, showed no consistent changes across clinical groups (Table 2) and were stable over time (no significant time effects).

To identify additional circulating molecular alterations associated with FFI, a subset of 88 longitudinal samples (36 from five non-carriers and 52 from 12 mutation carriers) was analyzed using the NULISA CNS Disease panel, which simultaneously quantifies markers associated with early neurodegeneration and neuroinflammation within a single assay. Of the 120 proteins included in the panel, 116 (96.7%) were detectable. Comparison of samples from asymptomatic mutation carriers and non-carriers identified 28 significantly altered proteins, including 15 upregulated and 13 downregulated targets (Fig. 4A). Upregulated proteins included neuronal structural markers such as neurofilament heavy and light chains (NEFH and NEFL), as well as TIMP3, GDNF, IL-12p70, pTau-181, pTau-231, and CCL2. Downregulated proteins included VGF, SFRP1, IL-9, IL-7, SMOC1, IL-6R, FCN2, ACHE, NPTX2, CXCL10, IL-2, YWHAG, and NCAM1.

**Figure 4.**
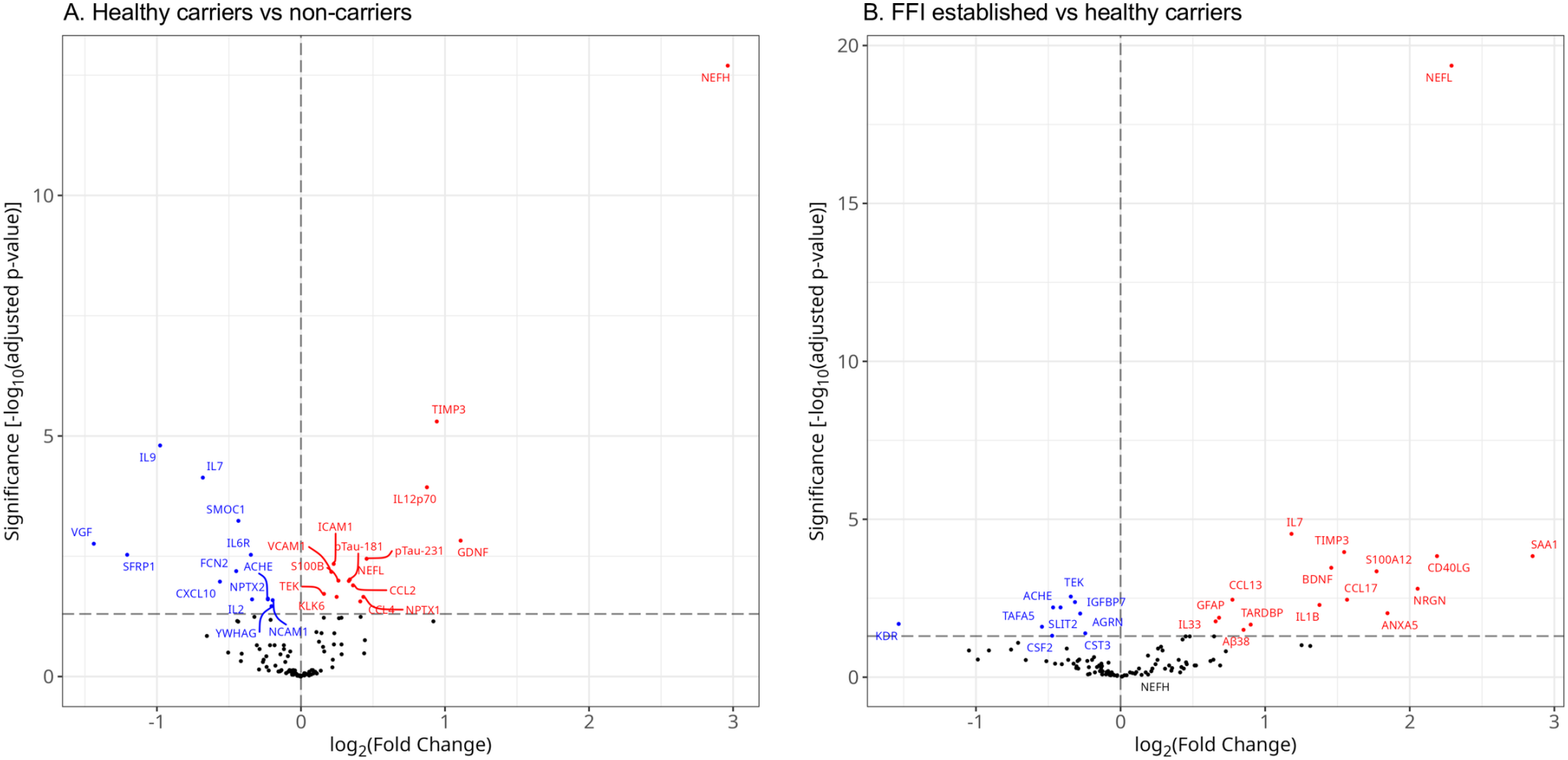
Differential blood protein levels between healthy carriers and non-carriers, and between FFI patients and healthy carriers. Volcano plots showing differential protein expression between (A) healthy D178N mutation carriers (n = 37) and non-carriers (n = 36), and (B) patients with established FFI (n = 11) and healthy carriers. Red and blue dots indicate significantly differentially expressed proteins, with FDR-adjusted P < 0.05 (dashed horizontal line). Red dots represent upregulated proteins and blue dots represent downregulated proteins (vertical dashed line marks log2FC = 0).

Comparison of samples from early FFI and healthy carriers identified a more restricted signature, with NEFL (NfL) being the only protein significantly increased (Supplementary Fig. S2). In contrast, samples from patients with established FFI exhibited broader proteomic alterations, with 16 proteins significantly upregulated and 9 downregulated (Fig. 4B). Upregulated proteins included SAA1, NEFL, CD40LG, NRGN, ANXA5 and BDNF. Downregulated proteins included KDR, TEK, ACHE, IGFBP7, TAFA5, SLIT2, AGRN, CSF2, and CST3 (Fig. 4B). Across comparisons, NfL levels were already slightly elevated in asymptomatic carriers relative to non-carriers and increased further in early and established FFI, showing progressively larger fold changes across disease stages, consistent with the findings obtained using targeted Simoa measurements.

Longitudinal analysis of NPQ trajectories in phenoconverters did not identify any protein that consistently changed prior to or immediately surrounding disease onset. Except for NfL, which demonstrated a reproducible increase at phenoconversion, other differentially expressed proteins showed heterogeneous and nonuniform temporal patterns across individuals, indicating substantial inter-individual variability and limited utility as standalone predictors of imminent clinical conversion (Supplementary Fig. S3).

## Discussion

The present study provides a longitudinal characterization of circulating protein changes across the clinical spectrum of FFI, integrating targeted assays with multiplex proteomic profiling in asymptomatic mutation carriers, phenoconverters, and symptomatic patients. By combining repeated blood sampling with targeted and multiplex measurements, we sought to define molecular alterations that precede and accompany clinical disease.

NfL emerged as the most robust and reproducible marker of symptomatic disease. Its marked increase around clinical onset and further elevation during symptomatic disease are consistent with ongoing axonal injury. Although healthy mutation carriers had modestly higher NfL levels than non-carriers, this difference was not statistically significant, and phenoconverters did not show a consistent progressive increase immediately preceding symptom onset. Rather, NfL increased most prominently around phenoconversion and continued to rise thereafter, indicating that measurable neuroaxonal injury in blood becomes evident around clinical disease manifestation. Although NfL levels clearly increased over follow-up, we did not detect significant differences in longitudinal trajectories among clinical groups, which may reflect the limited statistical power imposed by the small number of individuals and repeated measurements available in this ultrarare disease. BD-tau, a blood-based marker of brain-derived neuronal injury that is particularly associated with Alzheimer’s disease-type neurodegeneration and amyloid-related pathology ^28^, was also elevated in both early and established FFI. This finding is consistent with recent reports of increased plasma BD-tau in patients with rapidly progressive genetic prion diseases ^21^. However, in our FFI cohort, BD-tau did not exhibit the clear stage-dependent increase observed for NfL. The different trajectories of these two markers may reflect differences in the biological processes they capture and/or in their temporal kinetics during prion disease progression. Thus, although both markers reflect neuronal injury, NfL appears to provide a more sensitive readout of the progressive neuronal damage underlying the rapid clinical deterioration of FFI, whereas BD-tau may capture a more restricted or temporally distinct component of the disease process.

The different patterns of NfL and GFAP are also noteworthy in the context of findings from other neurodegenerative diseases. In autosomal dominant Alzheimer’s disease, plasma GFAP has been reported to increase during the presymptomatic phase, preceding changes in NfL and phosphorylated tau, suggesting that it may reflect earlier disease-associated processes ^29^. In our FFI cohort, by contrast, NfL was the strongest marker of symptomatic disease, whereas GFAP was significantly elevated only in established FFI and did not show a consistent presymptomatic increase. These differences may reflect the distinct pathological processes and temporal dynamics of the two diseases, and highlight that the relative performance of circulating biomarkers may depend on the underlying disease context.

Multiplex NULISAseq profiling revealed a broader spectrum of circulating protein alterations beyond NfL. Asymptomatic carriers showed changes involving neuronal and axonal biology, including NEFH, NEFL, pTau-181, and pTau-231, as well as synaptic structure and neuronal signaling proteins such as NPTX1, NPTX2, NCAM1, and YWHAG. NEFH and NEFL encode the heavy and light subunits, respectively, of neurofilaments, major structural components of neuronal axons. Both proteins were increased in asymptomatic carriers, with a more pronounced change in NEFH. This pattern may reflect early neuroaxonal stress, potentially involving the release of neurofilament subunits, although its significance remains unclear. Alterations were also detected in proteins related to glial and immune/inflammatory signaling, including S100B, IL-12p70, CCL2, and CCL4, and in cell adhesion and vascular/endothelial signaling proteins such as ICAM1, VCAM1, and TEK. The direction of these changes was heterogeneous, with several immune-related proteins decreased rather than increased, arguing against a uniform inflammatory signature. These findings indicate that molecular alterations associated with the disease process may be detectable in blood before overt clinical disease, but their heterogeneous longitudinal trajectories do not define a consistent signature of imminent phenoconversion.

As disease progresses, the circulating protein signature expands substantially. Early symptomatic FFI was characterized by relatively limited changes, dominated by increased NEFL, whereas established disease showed broader alterations across several biological domains. These included neuronal and axonal injury and synaptic/neuronal signaling, represented by NEFL, NRGN, BDNF, TAFA5, and ACHE; glial and immune/inflammatory signaling, including GFAP, CST3, IL1B, IL7, IL33, CSF2, CCL13, CCL17, and CD40LG, together with SAA1 and S100A12; and neurovascular/endothelial pathways, including KDR, TEK, and IGFBP7. Additional alterations involved extracellular matrix and tissue remodeling, including TIMP3 and ANXA5, as well as AGRN and SLIT2, which have overlapping roles in neuronal, synaptic, and extracellular matrix biology. This progressive expansion of the circulating signature is consistent with increasing biological perturbation as clinical disease becomes established, although circulating proteins cannot by themselves distinguish their cellular sources or the mechanisms underlying their release.

A strength of the study is the longitudinal characterization of a well-defined FFI cohort spanning presymptomatic and symptomatic stages, including documented phenoconversion, with targeted and multiplex measurements performed within the same individuals.

Several limitations should be acknowledged. Italian samples included both plasma and serum collected longitudinally. Although no systematic matrix-related differences were observed in targeted analyses, consistent with previous studies showing comparable NfL levels in matched serum and plasma samples ^30,31^, and normalization procedures were applied to multiplex data, residual matrix-related variability cannot be excluded. In addition, many Italian participants were enrolled in the DOXIFF preventive trial and received long-term doxycycline treatment. The completed DOXIFF study indicates that doxycycline does not prevent disease onset, although age-at-onset analyses suggest a delay compared with historical cohorts, without clear modification of disease course in converters (Forloni et al., under revision). While no consistent treatment-related effects on biomarker trajectories were detected, subtle modulation cannot be completely ruled out. Finally, because FFI pathology is confined to the CNS, circulating biomarkers provide an indirect measure of central disease processes. Integration with CSF biomarkers and neuroimaging will therefore be important to further refine temporal staging and predictive models. Moreover, although the molecular mechanism of prion propagation is shared across prion diseases, biomarker profiles and their temporal dynamics may vary among disease subtypes, limiting the generalizability of the present findings.

These findings have implications for clinical research and therapeutic development. Plasma NfL may provide a useful progression or pharmacodynamic biomarker for interventional trials in genetic prion diseases, whereas the lack of a consistent prodromal signature underscores the need for better predictors of phenoconversion. Future studies should assess whether longitudinal multi-analyte profiles, integrated with imaging, CSF, electrophysiological, or neuropsychiatric measures, can improve prediction of disease onset, particularly in larger international cohorts.

## Acknowledgments

We thank all research participants for donating their time and biofluids to this study. We particularly acknowledge the contribution of the Associazione Familiari Insonnia Familiare Fatale (AFIFF) and Fundación Española de Enfermedades Priónicas (FEEP) to participant recruitment, long-term engagement, and support for participants and affected families. We also thank Alamar Biosciences for performing the initial analysis of the NULISAseq data. Finally, we acknowledge the Basque Biobank (www.biobancovasco.bioef.eus), integrated into the ISCIII Biobank and Biomodels Platform (PT23/00013), for its collaboration in sample collection, storage, and management.

ChatGPT (OpenAI) was used to assist with language editing and refinement of the manuscript, including improving clarity, grammar, and readability. It was not used for data analysis, interpretation of results, or generation of scientific conclusions. The authors critically reviewed and edited all AI-assisted text and take full responsibility for the accuracy, integrity, and content of the manuscript.

## Author Contributions

G.L., M.F., I.Ra., L.P., E.Bu., G.B., F.M., and M.C. collected samples and performed genetic screening and biomarker analyses. I.Ro., V.A., and G.D.F. followed the Italian FFI cohort and conducted clinical evaluations. I.Ro., V.A., G.F., and R.C. maintained communication with Italian FFI families, informing them about the aims and outcomes of the research. J.C., H.E., and I.K.Z. maintained communication with Spanish FFI families and informed them about the aims and outcomes of the research. I.K.Z. conducted clinical evaluations of the Spanish FFI cohort. V.B. contributed to the supervision of the targeted biomarker studies. E.Bi. performed the statistical analyses of the targeted biomarkers. L.S., I.H., and S.A. performed the NULISA data analysis. R.C. conceived and directed the study and wrote the manuscript. All authors reviewed and edited the manuscript.

## Data availability

Full biomarker values for all participants will be made available to qualified investigators with ethical approval and a data use agreement upon request.

