## Supplementary for "Blood Biomarkers in Fatal Familial Insomnia: Longitudinal Analysis and Ultrasensitive Multiplex Profiling"

**Supplemental material**

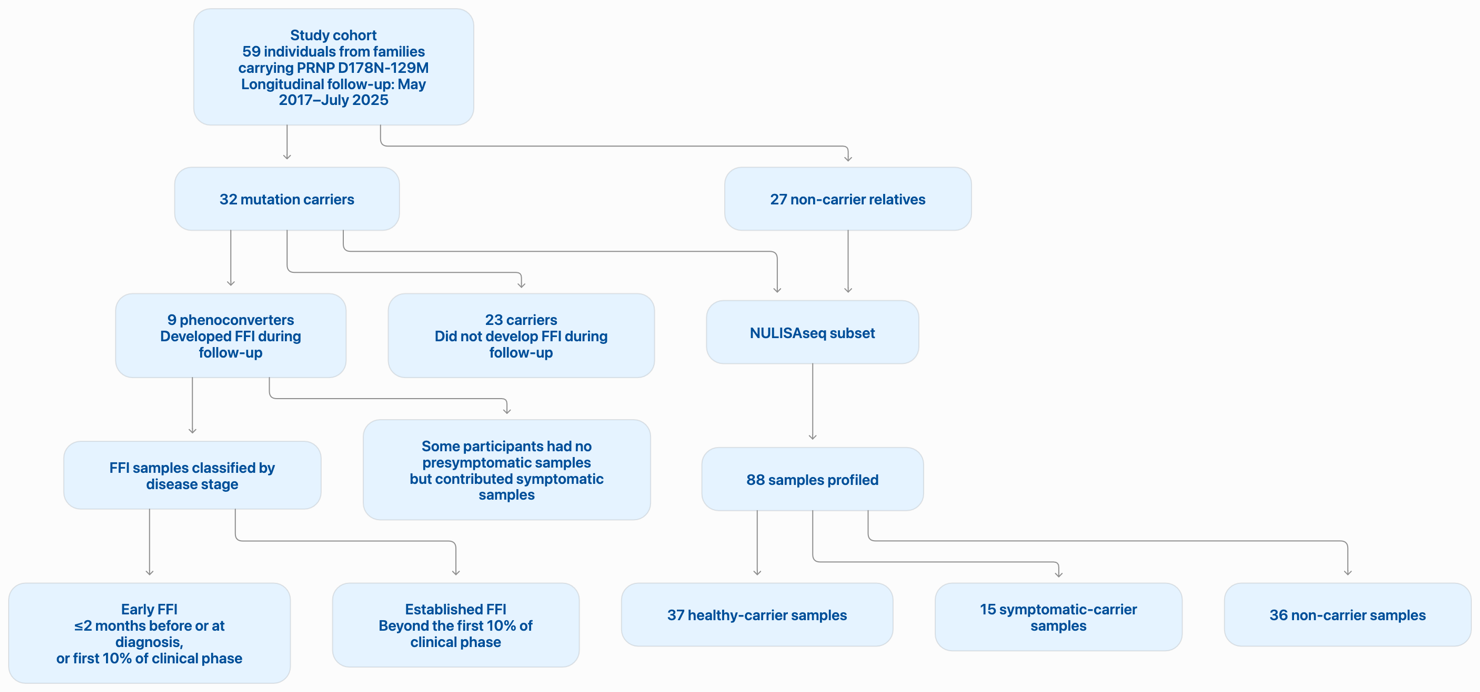

**Supplementary Figure S1. Study cohort, clinical classification and selection of samples for NULISAseq profiling.**

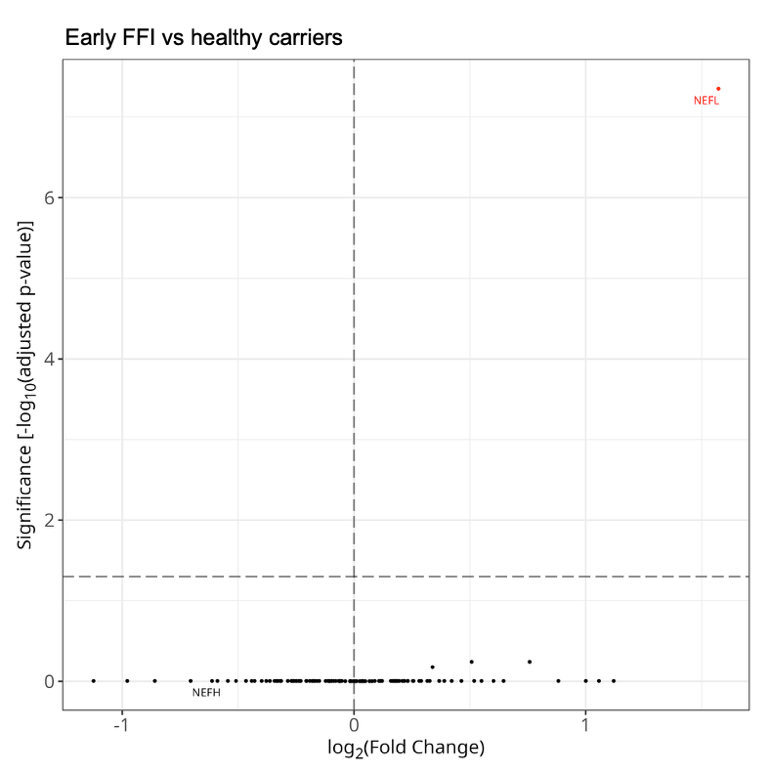

**Supplementary Figure S2. Differential expression analysis identifies elevated NfL levels in early symptomatic FFI patients compared with healthy carriers.** Volcano plot showing differential protein expression between patients with early FFI (n = 4) and healthy carriers (n = 37). NEFL (red) was the only protein significantly differentially expressed (FDR-adjusted P < 0.05; dashed horizontal line).

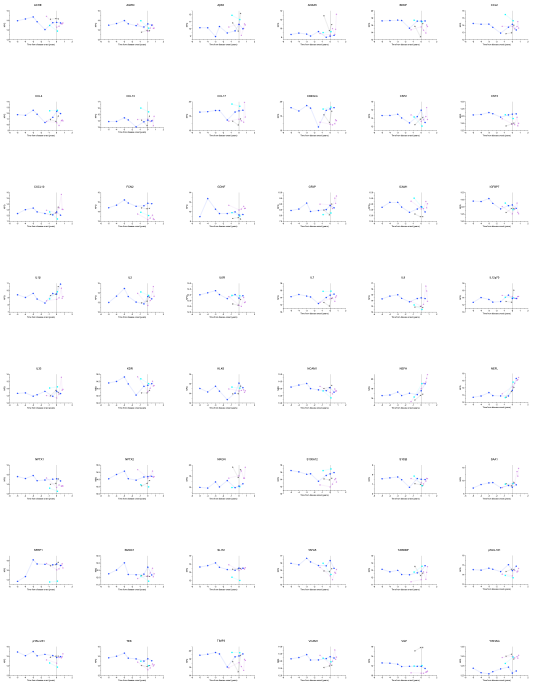

**Supplementary Figure S3. Trajectories of altered NULISA targets in longitudinal blood samples.** Longitudinal changes in proteins differentially expressed between healthy carriers and non-carriers, and between FFI patients and healthy carriers, in four individuals who phenoconverted. Individual protein plots are displayed in alphabetical order.
